# Influence of Clinical Photograph Evaluation on the Histopathological Diagnosis of Leprosy

**DOI:** 10.64898/2026.12.01.26369422

**Authors:** Thiago Mourao Lopes Petillo, Nayara Sousa Lopes Petillo, Paulo Antonio Contente, Antonio Pedro Mendes Schettini

**Author notes:** **Corresponding Author:** Thiago Mourao Lopes Petillo, MD. Department of Dermatopathology, Fundacao de Dermatologia Tropical e Venereologia Alfredo da Matta (FUAM), Manaus, AM, Brazil.

## Abstract

**Background:** Histopathological examination plays a critical role in confirming and classifying leprosy, particularly in early or atypical clinical presentations. However, clinicopathological discordance remains frequent across the Ridley-Jopling spectrum, and the impact of providing macroscopic clinical photographs alongside histological slides is not fully established.

**Objective:** To evaluate whether concurrent assessment of clinical lesion photographs influences the histopathological classification and intra- and inter-observer agreement in leprosy.

**Methods:** This retrospective, observational, cross-sectional agreement study evaluated skin biopsy slides (stained with hematoxylin-eosin and Wade methods) and standardized anonymized clinical photographs from 100 patients diagnosed at Fundacao Alfredo da Matta (FUAM), Manaus, Brazil. Two experienced dermatopathologists independently classified all 100 cases according to the Ridley-Jopling criteria and operational categories (paucibacillary vs. multibacillary) under two conditions separated by a 6-month washout interval: microscopic examination alone and microscopic examination combined with clinical photographs. Intra- and inter-observer concordance was quantified using Cohen’s kappa coefficient.

**Results:** Across the six Ridley-Jopling categories, overall intra-observer agreement between evaluations without and with clinical photographs was moderate for Observer 1 (kappa = 0.411; 95% CI: 0.323-0.499; p < 0.001) and Observer 2 (kappa = 0.573; 95% CI: 0.466-0.681; p < 0.001). Highest concordance occurred in indeterminate leprosy (kappa = 0.658 and 0.784), whereas mid-borderline (BB) and borderline lepromatous (BL) forms showed the lowest reproducibility. When grouped into operational paucibacillary versus multibacillary classifications, intra-observer agreement increased markedly to substantial and almost perfect levels (Observer 1: kappa = 0.675, 95% CI: 0.480-0.869; Observer 2: kappa = 0.930, 95% CI: 0.735-1.000; p < 0.001). Inter-observer agreement for operational classification was substantial without photographs (kappa = 0.719; 95% CI: 0.526-0.911) and moderate with photographs (kappa = 0.547; 95% CI: 0.359-0.735).

**Conclusion:** Providing clinical photographs during microscopic review shifts classification across adjacent borderline subtypes in the Ridley-Jopling spectrum, while operational assignment into paucibacillary or multibacillary regimens remains highly reproducible.

## 1. Introduction

Leprosy is a chronic infectious disease caused by *Mycobacterium leprae*, characterized by slow progression and substantial potential for peripheral nerve damage and physical disability (1). Although epidemiological surveillance in Brazil indicates a gradual decline in transmission intensity, case detection rates remain high in endemic areas, particularly across the North, Central-West, and Northeast regions (1).

In routine clinical settings, diagnosis relies primarily on cutaneous and neurological signs resulting from the host’s cell-mediated immune response to intracellular parasitism (1). Nevertheless, in early stages, paucibacillary presentations, or atypical lesions, histopathological examination of skin biopsies is often indispensable to confirm clinical suspicion, establish prognosis, and assign patients to appropriate multidrug therapy regimens (2, 3).

Previous investigations evaluating the correlation between clinical and histopathological diagnoses across the Ridley-Jopling spectrum (4) have consistently demonstrated variable concordance, typically ranging from 42.9% to 70.0% overall, with higher agreement at the polar tuberculoid (TT) and lepromatous (LL) ends and markedly lower concordance within the immunologically unstable borderline spectrum (5-10). While molecular techniques such as in situ hybridization and polymerase chain reaction enhance bacillary detection (11, 12), optimizing standard clinicopathological correlation remains essential in endemic referral centers.

In dermatopathology, access to macroscopic clinical photographs has been shown to improve diagnostic accuracy and inter-observer reproducibility in inflammatory dermatoses and melanocytic neoplasms (13-15). However, whether concurrent viewing of clinical lesion photographs alters histopathological classification in leprosy has not been systematically quantified. Therefore, this study aimed to evaluate the influence of clinical photograph evaluation on intra- and inter-observer agreement in the histopathological diagnosis of leprosy.

## 2. Methods

### 2.1 Study Design, Setting, and Population

This retrospective, cross-sectional, observational agreement study was conducted at the Department of Dermatopathology of Fundacao de Dermatologia Tropical e Venereologia Alfredo da Matta (FUAM), a tertiary referral center for leprosy in Manaus, Amazonas, Brazil. Based on an annual institutional volume of approximately 305 diagnostic skin biopsies, a sample of 100 patients evaluated in 2009 was selected (assuming 90% expected agreement, 5% margin of error, and 95% confidence level). Eligible cases included patients who underwent skin biopsy for histopathological confirmation of leprosy and had standardized clinical lesion photographs archived in the institutional database. Biopsies exhibiting technical artifacts precluding microscopic interpretation or photographs lacking sufficient resolution to identify dermatological lesion morphology were excluded.

### 2.2 Ethical Considerations

The study protocol was approved by the Research Ethics Committee (Comite de Etica em Pesquisa) of Fundacao Alfredo da Matta (Approval No. 003/2011). Because the investigation utilized anonymized archival slides and de-identified clinical photographs taken at angles preventing patient identification, the requirement for informed consent was waived.

### 2.3 Microscopic and Macroscopic Evaluation Protocol

Archived skin biopsy slides stained with hematoxylin-eosin (H&E) and the Wade method for acid-fast bacilli were retrieved from the FUAM histopathology laboratory. Two board-certified dermatopathologists with extensive expertise in leprosy pathology (Observer 1: PAC; Observer 2: APMS) independently examined all 100 cases using the same optical microscope under standardized diagnostic criteria based on the Ridley-Jopling classification (4): indeterminate (I), polar tuberculoid (TT), borderline tuberculoid (BT), mid-borderline (BB), borderline lepromatous (BL), and polar lepromatous (LL). When multiple slides existed for a single patient, the most severe histological pole was recorded.

Each observer performed two blinded reading sessions separated by a 6-month washout interval: first evaluating the histological slides alone (without clinical photographs), and subsequently re-evaluating the slides paired with the patient’s anonymized clinical lesion photographs. Neither observer had access to the attending clinician’s original chart diagnosis during either session.

### 2.4 Statistical Analysis

Intra-observer agreement (comparing readings without vs. with clinical photographs) and inter-observer agreement (comparing Observer 1 vs. Observer 2) were assessed using Cohen’s kappa statistic with 95% confidence intervals (95% CI) and chi-square tests in Epi Info software (CDC, Atlanta, GA, USA). Analyses were conducted both across the six Ridley-Jopling categories and after dichotomization into operational World Health Organization treatment groups: paucibacillary (I, TT, BT) versus multibacillary (BB, BL, LL). Statistical significance was set at p < 0.05.

## 3. Results

A total of 100 paired sets of histological slides and clinical photographs were analyzed by both dermatopathologists. Across the six Ridley-Jopling classifications, Observer 1 demonstrated exact intra-observer agreement between evaluations without and with clinical photographs in 52 of 100 cases (52.0%; chi-square = 135.94, df = 25, p < 0.001) (Table 1). Category-specific concordance for Observer 1 was highest for indeterminate leprosy (I: 57.1%; kappa = 0.658) and polar lepromatous leprosy (LL: 66.7%; kappa = 0.497), whereas borderline forms showed frequent reclassification across adjacent subtypes, particularly mid-borderline (BB: kappa = 0.083) and borderline tuberculoid (BT: kappa = 0.342) (Table 3). Overall intra-observer kappa across all six categories for Observer 1 was 0.411 (95% CI: 0.323-0.499; p < 0.001).

**Table 1.** Intra-observer comparison of histopathological diagnoses without versus with clinical photographs for Observer 1 across Ridley-Jopling categories (n = 100).

| **Without Photo \ With Photo** | **I** | **TT** | **BT** | **BB** | **BL** | **LL** | **Total** |
|---|---|---|---|---|---|---|---|
| **I** | 8 (57.1%) | 0 (0.0%) | 2 (14.3%) | 3 (21.4%) | 1 (7.1%) | 0 (0.0%) | 14 (100.0%) |
| **TT** | 0 (0.0%) | 11 (52.4%) | 8 (38.1%) | 2 (9.5%) | 0 (0.0%) | 0 (0.0%) | 21 (100.0%) |
| **BT** | 1 (4.0%) | 5 (20.0%) | 14 (56.0%) | 4 (16.0%) | 1 (4.0%) | 0 (0.0%) | 25 (100.0%) |
| **BB** | 0 (0.0%) | 0 (0.0%) | 0 (0.0%) | 1 (100.0%) | 0 (0.0%) | 0 (0.0%) | 1 (100.0%) |
| **BL** | 0 (0.0%) | 0 (0.0%) | 5 (15.2%) | 9 (27.3%) | 14 (42.4%) | 5 (15.2%) | 33 (100.0%) |
| **LL** | 0 (0.0%) | 0 (0.0%) | 0 (0.0%) | 0 (0.0%) | 2 (33.3%) | 4 (66.7%) | 6 (100.0%) |
| **Total** | **9 (9.0%)** | **16 (16.0%)** | **29 (29.0%)** | **19 (19.0%)** | **18 (18.0%)** | **9 (9.0%)** | **100 (100.0%)** |

For Observer 2, exact intra-observer agreement across the six Ridley-Jopling classifications was achieved in 70 of 100 cases (70.0%; chi-square = 181.96, df = 25, p < 0.001) (Table 2). The highest category-specific concordance was observed in indeterminate leprosy (I: kappa = 0.784) and polar lepromatous leprosy (LL: kappa = 0.750), while mid-borderline (BB: kappa = −0.010) and polar tuberculoid (TT: kappa = 0.364, with 11 of 17 cases reclassified as BT when viewing clinical photographs) exhibited lower agreement (Table 3). Overall intra-observer kappa across the six categories for Observer 2 was 0.573 (95% CI: 0.466-0.681; p < 0.001).

**Table 2.** Intra-observer comparison of histopathological diagnoses without versus with clinical photographs for Observer 2 across Ridley-Jopling categories (n = 100).

| **Without Photo \ With Photo** | **I** | **TT** | **BT** | **BB** | **BL** | **LL** | **Total** |
|---|---|---|---|---|---|---|---|
| **I** | 6 (66.7%) | 0 (0.0%) | 3 (33.3%) | 0 (0.0%) | 0 (0.0%) | 0 (0.0%) | 9 (100.0%) |
| **TT** | 0 (0.0%) | 6 (35.3%) | 11 (64.7%) | 0 (0.0%) | 0 (0.0%) | 0 (0.0%) | 17 (100.0%) |
| **BT** | 0 (0.0%) | 4 (9.3%) | 37 (86.0%) | 1 (2.3%) | 1 (2.3%) | 0 (0.0%) | 43 (100.0%) |
| **BB** | 0 (0.0%) | 0 (0.0%) | 0 (0.0%) | 0 (0.0%) | 1 (100.0%) | 0 (0.0%) | 1 (100.0%) |
| **BL** | 0 (0.0%) | 0 (0.0%) | 1 (11.1%) | 0 (0.0%) | 5 (55.6%) | 3 (33.3%) | 9 (100.0%) |
| **LL** | 0 (0.0%) | 0 (0.0%) | 0 (0.0%) | 0 (0.0%) | 5 (23.8%) | 16 (76.2%) | 21 (100.0%) |
| **Total** | **6 (6.0%)** | **10 (10.0%)** | **52 (52.0%)** | **1 (1.0%)** | **12 (12.0%)** | **19 (19.0%)** | **100 (100.0%)** |

**Table 3.**
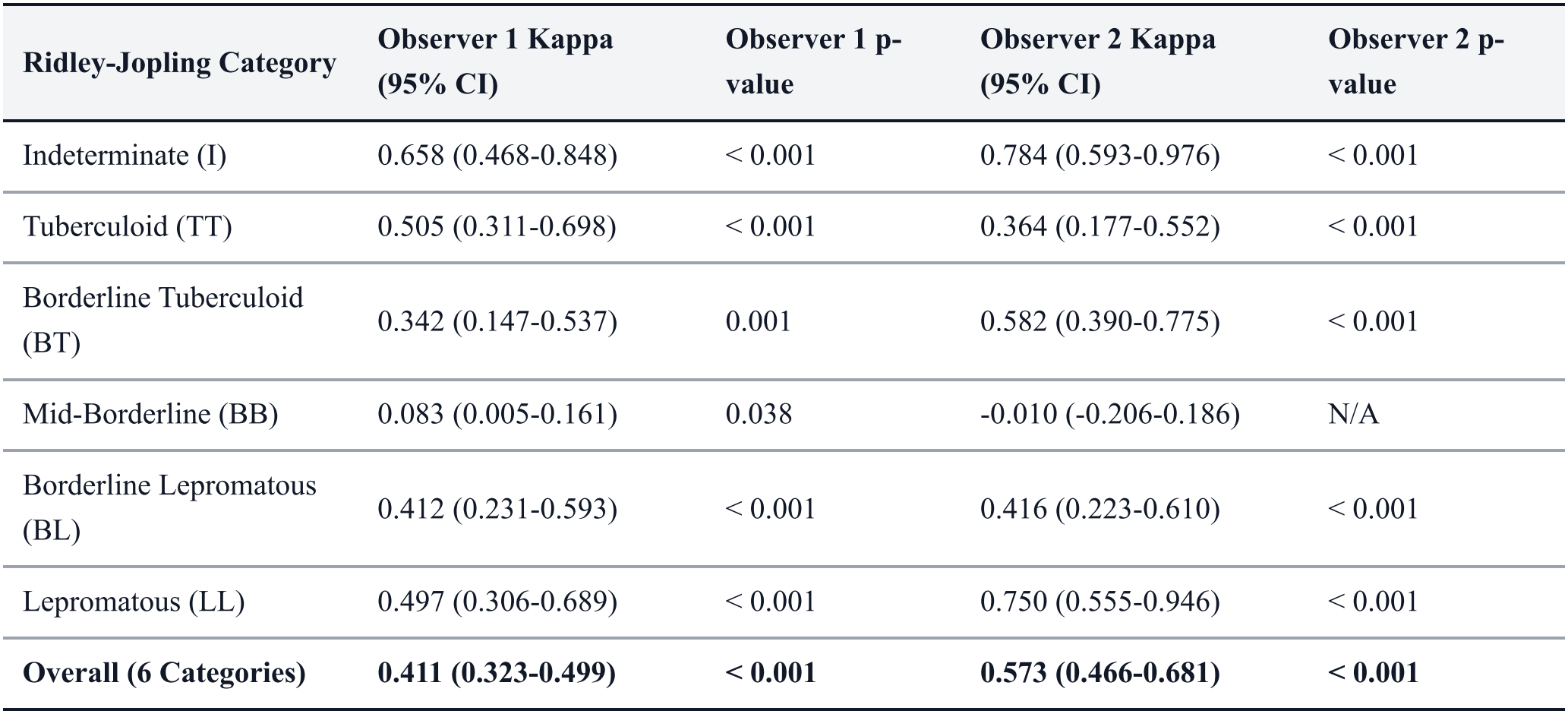
Category-specific and overall intra-observer Cohen’s kappa values comparing histopathological classification without versus with clinical photographs.

| **Ridley-Jopling Category** | **Observer 1 Kappa (95% CI)** | **Observer 1 p-value** | **Observer 2 Kappa (95% CI)** | **Observer 2 p-value** |
|---|---|---|---|---|
| Indeterminate (I) | 0.658 (0.468-0.848) | < 0.001 | 0.784 (0.593-0.976) | < 0.001 |
| Tuberculoid (TT) | 0.505 (0.311-0.698) | < 0.001 | 0.364 (0.177-0.552) | < 0.001 |
| Borderline Tuberculoid (BT) | 0.342 (0.147-0.537) | 0.001 | 0.582 (0.390-0.775) | < 0.001 |
| Mid-Borderline (BB) | 0.083 (0.005-0.161) | 0.038 | -0.010 (-0.206-0.186) | N/A |
| Borderline Lepromatous (BL) | 0.412 (0.231-0.593) | < 0.001 | 0.416 (0.223-0.610) | < 0.001 |
| Lepromatous (LL) | 0.497 (0.306-0.689) | < 0.001 | 0.750 (0.555-0.946) | < 0.001 |
| **Overall (6 Categories)** | **0.411 (0.323-0.499)** | **< 0.001** | **0.573 (0.466-0.681)** | **< 0.001** |

When diagnoses were consolidated into operational paucibacillary versus multibacillary groups, intra-observer agreement increased substantially for both pathologists (Table 4). Observer 1 maintained concordant operational classification in 84.0% of cases (81.7% paucibacillary; 87.5% multibacillary; kappa = 0.675, 95% CI: 0.480-0.869, p < 0.001), while Observer 2 achieved 97.0% agreement (97.1% paucibacillary; 96.8% multibacillary; kappa = 0.930, 95% CI: 0.735-1.000, p < 0.001). Inter-observer agreement between the two dermatopathologists on operational classification was substantial when reading slides without photographs (kappa = 0.719; 95% CI: 0.526-0.911; p < 0.001) and moderate when photographs were incorporated (kappa = 0.547; 95% CI: 0.359-0.735; p < 0.001).

**Table 4.** Intra- and inter-observer agreement for operational classification (paucibacillary vs. multibacillary) without and with clinical photographs (n = 100).

| **Comparison** | **Agreement (%)** | **Cohen's Kappa** | **95% CI** | **p-value** |
|---|---|---|---|---|
| Intra-observer 1 (Without vs. With Photo) | 84.0% | 0.675 | 0.480-0.869 | < 0.001 |
| Intra-observer 2 (Without vs. With Photo) | 97.0% | 0.930 | 0.735-1.000 | < 0.001 |
| Inter-observer (Without Clinical Photo) | 86.0% | 0.719 | 0.526-0.911 | < 0.001 |
| Inter-observer (With Clinical Photo) | 77.0% | 0.547 | 0.359-0.735 | < 0.001 |

## 4. Discussion

This study demonstrates that incorporating macroscopic clinical lesion photographs into the dermatopathological review of leprosy exerts a measurable influence on subclassification across the Ridley-Jopling spectrum, yielding moderate overall intra-observer agreement (kappa = 0.411 and 0.573). Importantly, however, this diagnostic shift occurs predominantly between contiguous borderline categories rather than across the therapeutic threshold separating paucibacillary from multibacillary disease, where intra-observer concordance remained high (84.0% and 97.0%).

Our findings mirror the well-documented immunological and histological fluidity of borderline leprosy reported in classic clinicopathological correlation studies (5-10). Specifically, Kar et al. (5), Jerath and Desai (7), and Pandya and Tailor (8) observed robust concordance in indeterminate and polar forms alongside substantial diagnostic divergence in BB and BL cases. In our cohort, when clinical photographs revealed multiple polymorphic or asymmetrically distributed lesions, pathologists frequently reclassified focal tuberculoid granulomas from polar TT to BT, or shifted borderline infiltrates between BT, BB, and BL.

Interestingly, while previous studies in inflammatory dermatoses and melanocytic tumors reported increased inter-observer agreement when clinical images were supplied (13, 14), inter-observer kappa for operational classification in our leprosy series decreased from 0.719 (without photographs) to 0.547 (with photographs). This divergence likely reflects differences in how individual pathologists weigh macroscopic lesion morphology against subtle bacillary or neural findings in borderline cases, as well as the absence of an absolute diagnostic gold standard in leprosy (3, 15). Furthermore, variations in lesion lighting or photographic framing in routine clinical archives can introduce subjective interpretation bias if standardized clinical metadata (such as nerve palpation and thermal/pain sensitivity testing) are not simultaneously provided.

A key limitation of this study is the lack of an independent reference standard (such as molecular PCR confirmation or longitudinal immunological profiling) to determine whether diagnoses rendered with clinical photographs were closer to true biological status than microscopic evaluation alone. Nonetheless, our results underscore that while clinical photography enriches macroscopic context for subtyping, standardized histopathological criteria remain reliable for guiding operational multidrug therapy.

## 5. Conclusion

Concurrent evaluation of clinical photographs modifies histopathological subclassification across adjacent borderline categories of the Ridley-Jopling spectrum, resulting in moderate intra-observer agreement. Conversely, operational categorization into paucibacillary versus multibacillary leprosy remains highly reproducible regardless of photographic access, supporting the robustness of histopathological examination in guiding clinical treatment.

## Data Availability

All summary data supporting the findings of this study are included within the manuscript and its tables. The raw anonymized dataset, archival histopathological records, and de-identified clinical photographs are held by the authors and the Histopathology Laboratory of Fundacao de Dermatologia Tropical e Venereologia Alfredo da Matta (FUAM) and are available from the corresponding author upon reasonable request and subject to institutional ethics approval.

## Declarations

### Ethics Approval and Consent to Participate

Approved by the Research Ethics Committee of Fundacao de Dermatologia Tropical e Venereologia Alfredo da Matta (Approval No. 003/2011). Informed consent was waived due to the retrospective use of anonymized archival slides and de-identified clinical photographs.

### Author Contributions

TMLP and NSLP contributed to data collection, database management, statistical analysis, and manuscript drafting. PAC and APMS performed the dermatopathological evaluations, supervised the study design, and critically revised the manuscript. All authors read and approved the final version.

## Acknowledgments

Preliminary findings of this study were presented at the 51st Brazilian Congress of Medical Education (COBEM, 2013; *Rev Bras Educ Med*. 2013;37(4 Suppl 1):84).

